# Quantifying Confounder Influence and Residual Genotype-Phenotype Associations in AMR

**DOI:** 10.64898/2026.12.17.26370823

**Authors:** Ankit Thakur, Mahesh Kulharia

## Abstract

Genotype-phenotype associations derived from bacterial surveillance can reflect ancestry, co-carried resistance determinants, sampling structure and mobile DNA. We built and used AMRsift to examine how adjustment for lineage, resistance-feature cis-carriage, sampling epidemiology and genome-level mobile genetic element burden changes statistical support for genotype-phenotype associations in bacterial surveillance. Across six bacterial groups, 8061 feature-pair tests over 294 determinants and 55 antibiotics were fitted in 142 organism-antibiotic pairs. In the 100 pairs meeting the four-layer feasibility criterion, 678 of 3350 baseline-significant tests (20.2%) remained significant in the original direction. Another 101 (3.0%) remained significant with reversed signs, 2519 (75.2%) became nonsignificant while remaining estimable and 52 (1.6%) became inestimable. Same-direction retention ranged from 5.5% in *Enterobacter spp*. to 37.2% in *Staphylococcus aureus*. The leading contribution to change in coefficient magnitude varied by organism. Of the 678 retained tests, 292 qualified for a region or era comparison with at least two estimable block fits. Of these, 222 (76.0%) had a significant estimate in the original direction in at least one block and 49 (16.8%) in at least two blocks of a qualifying split. These within-registry results describe how support for an association depends on model specification and sampling context.

**Significance Statement:** Bacterial surveillance links genomic features to antibiotic susceptibility. These associations can depend on shared ancestry, cis-carried resistance features, sampling patterns and mobile genetic elements. Across 100 organism-antibiotic pairs eligible for four-layer adjustment, about one fifth of baseline-significant tests remained significant in the original direction. The adjustment domain with the largest contribution to coefficient change varied by organism. Tracking effect estimates, uncertainty and recurrence within the registry helps clarify how much the evidence for an association depends on the model and sampling context.

## Introduction

Bacterial genomic surveillance links antimicrobial susceptibility phenotypes to sequence data from related isolates. An observed association can reflect the effect of a resistance determinant, shared ancestry, cis-carriage of other determinants or differences in how isolates entered the registry. Bacterial genome-wide association studies have shown the importance of distinguishing lineage-level from locus-level signals, and tools such as pyseer provide ways to account for population structure (1, 2).

In 2018, Partridge et al. reviewed how plasmids, integrons, transposons, insertion sequences and integrative conjugative elements contribute to resistance-gene acquisition and spread in ESKAPEE pathogens (3). Their review provides a biological basis for the cis-carriage of resistance determinants. Subsequent studies examined how the composition of sequenced isolate collections affects resistance prediction. Hicks et al. evaluated how dataset and modelling choices influence the reliability of sequence-based susceptibility prediction (4). Lees et al. then used alignment-free unitigs and elastic-net regression to identify sets of associated features and predict phenotypes. The genetically diverse Global Pneumococcal Sequencing cohort yielded the weakest predictions in their comparison. They discussed lineage and cohort composition as possible explanations and evaluated sequence reweighting to address unequal lineage representation (5).

In 2022, Prosperi et al. found imbalances by species, country and collection year among 10,936 PATRIC records with tetracycline-class phenotypes. Under their stated causal assumptions, bias adjustment changed estimates for individual genetic signatures moderately and improved discrimination in some model comparisons. The authors cautioned that the benefit depends on the use case (6). In a complementary genomic analysis, Nielsen, Browne and Hansen developed the ARG-MOB scale from complete RefSeq genomes. The scale combines plasmid versus chromosomal location, proximity to insertion sequences, location within integrons and taxonomic dispersal. Efflux determinants generally scored low, and many β-lactamase homologues occurred without evidence of mobilisation. These findings illustrate why genomic context matters when interpreting the presence of a resistance-gene homologue (7).

In 2025, Johansson et al. reported that mobile genetic element (MGE) composition differed among bacterial lineages in a collection of 3,095 clinical isolates from 59 diagnostic units. They detected 102 resistance-associated elements in multiple species and identified 21 genomic regions containing resistance genes with evidence of potential mobilisation (8). Later that year, Yu, Wheeler and Barquist showed that biased sampling can entangle resistance status with phylogeny in training data. Adding genomes from other clades improved discrimination in their experiments, while substantial precision and recall biases persisted. The most predictive features also showed little overlap across clades (9). In 2026, Frouin et al. introduced ChoruMM, a multi-component linear mixed model that uses hierarchical clustering to represent shared and subgroup-specific relatedness. Simulations showed improved false-positive control with comparable or better detection in the settings studied. Calibration for binary phenotypes was evaluated preliminarily and requires further validation (10).

Together, these studies motivate questions about approach to quantify how genomic and epidemiological confounders shape genotype-phenotype associations in antimicrobial resistance. Whether a gene-phenotype association that is significant unadjusted remains significant once lineage, cis-carried mechanisms, sampling context and mobile-element burden are held fixed. **How much does each confounder domain contribute that is** the attenuation each of the four confounder accounts for. And finally whether a surviving association holds under a different model specification, against a null that preserves the confounding structure, and in isolates collected elsewhere.

We developed AMRsift to compare these four adjustment domains across six bacterial groups. We tracked which associations retained significance in the original direction, compared changes in coefficient magnitude and precision, and estimated the contribution of each domain to changes in coefficient magnitude. We also assessed sensitivity to alternative model specifications and examined whether retained associations recurred across sampling blocks within the registry.

## Results

### The registry and the screened cohort define different denominators

The assembly registry comprised 16,479 genomes with lineage and sampling records, of which 13,899 had documented completion across all five MGE annotation tools. The registry included 45 *Enterococcus faecium* assemblies, but this species contributed no analysed organism-antibiotic pair and is therefore outside the study’s scope. In the gene-placement audit, 9,592 of 9,606 inestimable gene-genome placement records came from genomes with no recorded screen and 14 from screened genomes; a missing screen is not evidence that an element is absent. This audit is separate from the statistical inestimability of an association coefficient, which is reported below.

The two plasmid callers agreed imperfectly: the mean within-assembly Jaccard overlap of contigs called plasmid by geNomad and MOB-suite was 0.29. Because the tools supply different kinds of evidence, the main analysis used genome-level burden, and gene-specific placement was evaluated separately under both agreement-based and either-caller definitions.

### One in five associations retains support in its original direction

Of 151 candidate organism-antibiotic pairs, nine were under-powered by the events-per-parameter criterion and were not fitted. All 142 remaining pairs were fitted through the four-layer sequence, covering 294 distinct determinants and 55 antibiotics. The main analysis is the 100 pairs designated eligible for four-layer analysis - 68 at ten or more minority-class events per parameter and 32 at five to fewer than ten - with cohorts from 146 to 7,926 isolates and 51 to 3,728 minority-class outcomes.

Of 3,350 baseline-significant tests in those 100 pairs, **678 (20.2%) retained significance in the original direction** (Fig. 1). The remaining tests divide into three outcomes that are not interchangeable: 101 (3.0%) stayed significant with a reversed coefficient, 2,519 (75.2%) became nonsignificant while remaining estimable, and 52 (1.6%) became inestimable. A further 177 tests were significant at the final step without being significant at baseline.

**Fig. 1:**
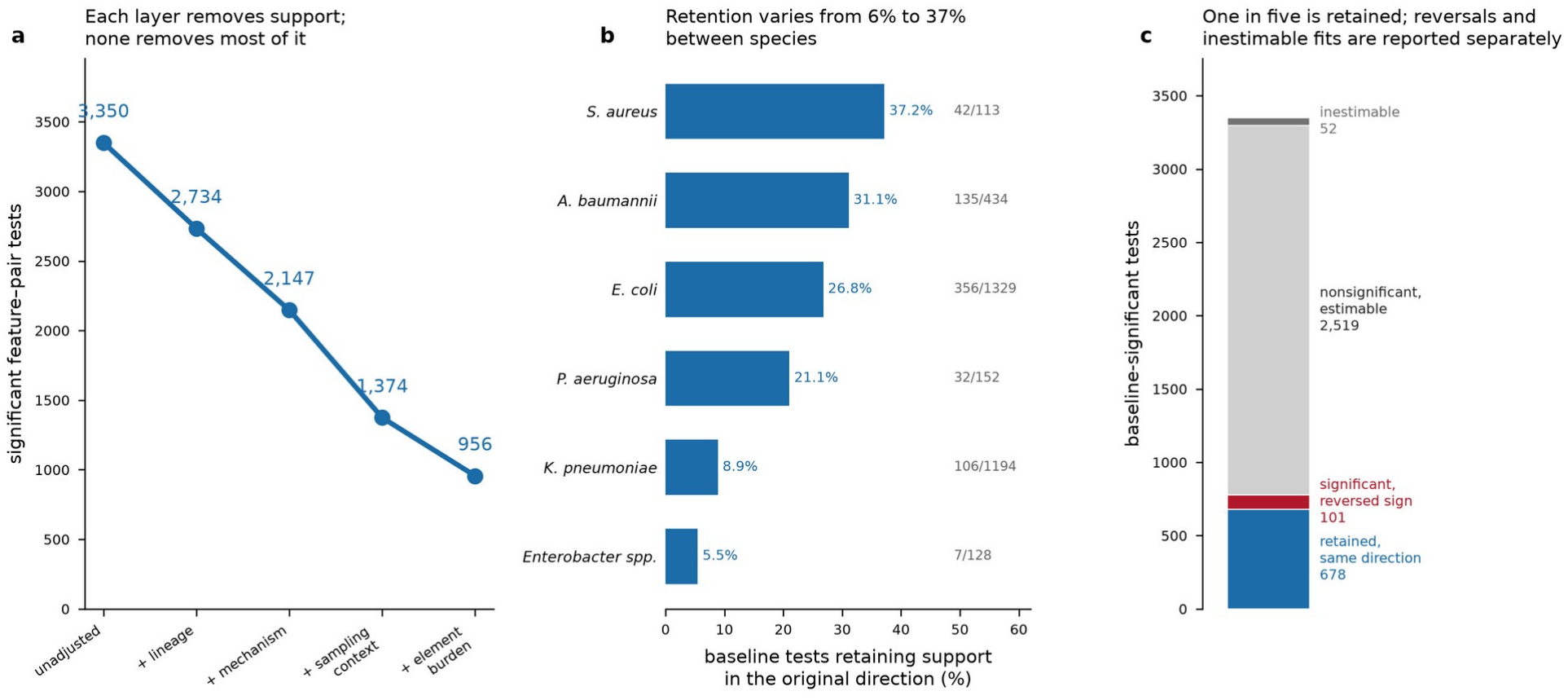
One in five baseline-significant associations retains support in its original direction. All panels use the 100 organism-antibiotic pairs eligible for four-layer analysis (3,350 baseline-significant tests). (**a**) Significant tests at each step of the cumulative adjustment sequence; totals count every significant test at that step, including tests that emerged after adjustment or reversed direction. (**b**) Percentage of baseline-significant tests retaining significance in the original direction, by organism; numerators and denominators are feature-pair tests. (**c**) Outcome of every baseline-significant test under the full model, classified once. Emergent tests (n = 177), which are significant at the final step without being significant at baseline, lie outside this denominator.

Support fell at every layer rather than at one - 3,350 significant tests before adjustment, 2,734 after lineage, 2,147 after mechanism co-occurrence, 1,374 after sampling epidemiology and 956 after element burden (Fig. 1a; these totals count all significant tests at each step, including emergent and reversed ones). No single layer accounted for more than a third of the decline.

Retention varied strongly across organisms (Fig. 1b): from 7 of 128 (5.5%) in *Enterobacter* spp. and 106 of 1,194 (8.9%) in *Klebsiella pneumoniae* to 135 of 434 (31.1%) in *Acinetobacter baumannii* and 42 of 113 (37.2%) in *S. aureus*. The median across pairs with at least one baseline signal was 21.1% (interquartile range 3.7-33.3%). Restricting to the 68 pairs at full precision gave 605 of 2,776 (21.8%); extending to all 142 fitted pairs gave 740 of 3,767 (19.6%). The headline is therefore not an artefact of including less well-powered cohorts.

### The leading contribution to coefficient change varies by organism

Shapley decomposition over all 16 subsets of the four layers yielded an exact decomposition, verified by the efficiency identity, for 3,694 of 3,767 baseline-significant tests; the 73 for which at least one subset model was inestimable were excluded rather than approximated.

The layer making the largest signed contribution to change in absolute log odds ratio differed by organism (Fig. 2a). Lineage led in 52.2% of *P. aeruginosa* tests and 2.8% of *Enterobacter* tests. Genome-level MGE burden led in 83.1% of *Enterobacter* tests and 10.1% of *P. aeruginosa* tests. *Escherichia coli* and *K. pneumoniae* were distributed more evenly across mechanism, epidemiology and burden. Pooled over all organisms, burden led for 35.9% of tests, sampling epidemiology for 28.4%, mechanism co-occurrence for 20.5% and **lineage for 15.2% - the smallest of the four**.

**Fig. 2:**
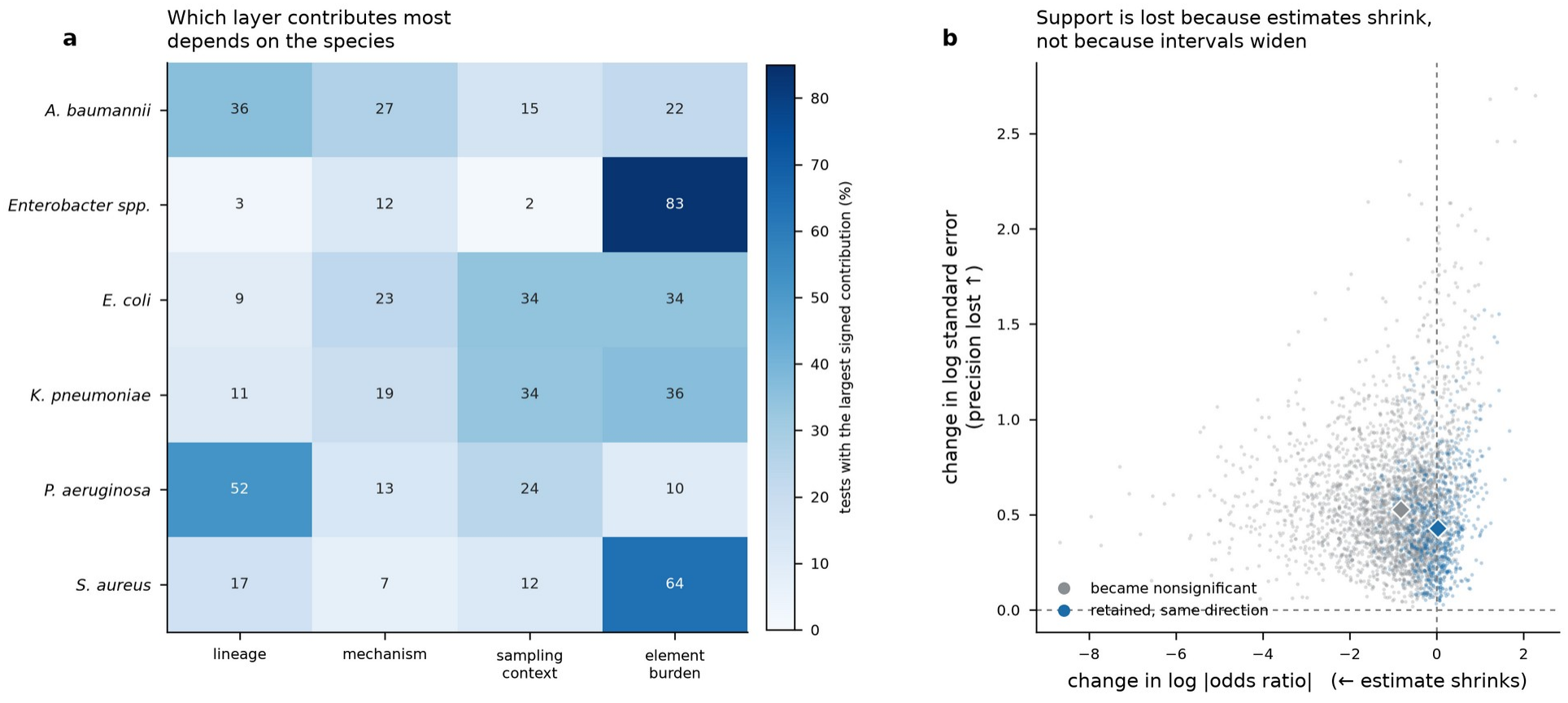
The leading layer depends on the organism, and lost support reflects attenuation more than lost precision. (**a**) Percentage of tests for which each layer made the largest signed contribution to the change in absolute log odds ratio, by organism; rows sum to 100 and use the 3,694 tests with an exact Shapley decomposition as denominators. (**b**) Change in log absolute odds ratio against change in log standard error between the baseline and full models, one point per test estimable at both endpoints, coloured by outcome; diamonds mark class medians. Points left of the vertical line have estimates that moved toward the null; points above the horizontal line lost precision.

### Loss of support is attenuation, not loss of precision

Adding covariates costs precision, which alone would reduce significance. We separated the two using the identity that the change in log absolute Wald statistic equals the change in log absolute coefficient minus the change in log standard error. The median final-to-baseline standard-error ratio was 1.62. For 65.8% of the 2,856 tests that became nonsignificant while remaining estimable, the change in absolute log odds ratio contributed more than the change in standard error (Fig. 2b). Among the 844 tests significant at both endpoints, the standard-error term was larger for 60.0%. This comparison describes which term moved more; it does not identify what caused the change in significance.

### Two cohorts, two trajectories, and what aggregate counts hide

In *E. coli* against ceftriaxone the number of significant features was 55 at baseline and 47, 45, 31 and 32 across the four steps; in *K. pneumoniae* against meropenem the corresponding counts were 61, 52, 42, 10 and 10 (Fig. 4a). The largest decline in both followed the addition of sampling epidemiology, and it was far larger in the meropenem pair. The final burden step increased the total by one in the ceftriaxone pair, so the sequence is not monotone - which is why an order-independent decomposition is required.

Feature-level results show why aggregate counts need interpretation. In the meropenem cohort, *bla*_KPC-3_ was significantly associated with resistance to nine of the 28 antibiotics it was tested against - including aminoglycosides, fluoroquinolones and tetracyclines, which a carbapenemase does not hydrolyse, and three associations in the protective direction. After full adjustment, **support was retained for exactly one: meropenem** (log odds ratio 3.52 to 3.23, final q = 0.0054; Fig. 4b). *bla*_KPC-2_ was baseline-significant against 15 antibiotics in the same species and retained none; it was nonsignificant for meropenem at both endpoints (baseline q = 0.865, final q = 0.923). *bla*_OXA-48_ changed direction and was nonsignificant at the final step (0.97 to -0.56, final q = 0.255). In the ceftriaxone cohort *bla*_CMY-2_ and *bla*_CTX-M-15_ retained positive support while *bla*_SHV-12_ did not (3.54 to 0.18, final q = 0.943). The comparator for an allele-level test includes carriers of sibling alleles with related activity, which is one reason a mechanistically real association can fail to retain support.

### Recurrence across specifications and sampling blocks

Significance verdicts were largely insensitive to re-specification: agreement with the primary specification was 96.8% when linear year replaced era, 95.7% when country replaced region, and 85.0% when lineage entered as Firth-penalised fixed effects rather than a random intercept. The primary specification called 941 tests significant at the final step against 956 and 903 for the time and geography variants and 455 for Firth fixed effects, so the lineage term is the consequential modelling choice. The median pair had 94.5% of its baseline-significant features carrying the same verdict across the variants in which they were estimable. These fits adjust within the baseline-selected feature family.

Block recurrence was assessed at the unique feature-pair level. Of the 678 retained associations, 292 had a region or era split with at least two estimable block fits. Within a qualifying split, 222 of 292 (76.0%) had at least one direction-matched significant block estimate and 49 (16.8%) had at least two. These are within-dataset checks: candidate features were selected on the pooled data, block regressions used Firth estimation without a lineage term, and pooled remainder blocks can combine regions or periods.

Against a null that shuffles the phenotype within lineage-by-region blocks, the per-feature rejection rate was 1.7% against a nominal 5%, indicating that the adjusted test is conservative once the dependence structure is preserved. 78 of the 134 pairs with at least one baseline signal produced more significant tests at the final step than the 95th percentile of their own null (Fig. 3a); the remaining 56 produced counts that block structure alone could generate. This diagnostic conditions on the baseline-selected feature family and does not establish programme-wide false discovery control.

**Fig. 3:**
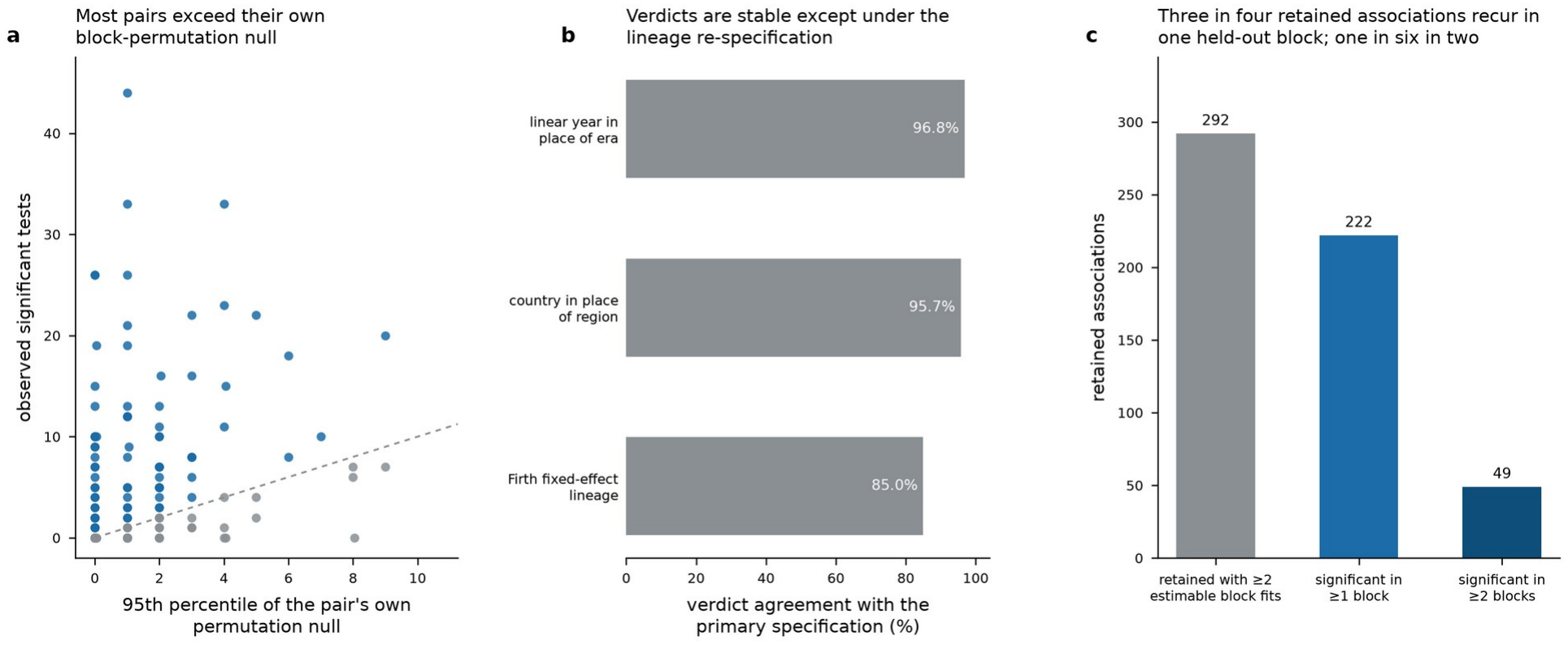
Recurrence under permutation, re-specification and sampling blocks. (**a**) Observed significant tests per pair against the 95th percentile of that pair’s own block-permutation null, shuffling the phenotype within lineage-by-region blocks; points above the dashed identity line exceed their own null. (**b**) Percentage of baseline-significant features whose final-step verdict matches the primary specification, under three alternative specifications. (**c**) Recurrence among the 678 retained associations: those with at least two estimable block fits in a region or era split, and of those, the number with direction-matched significant estimates in one and in two or more blocks.

**Fig. 4:**
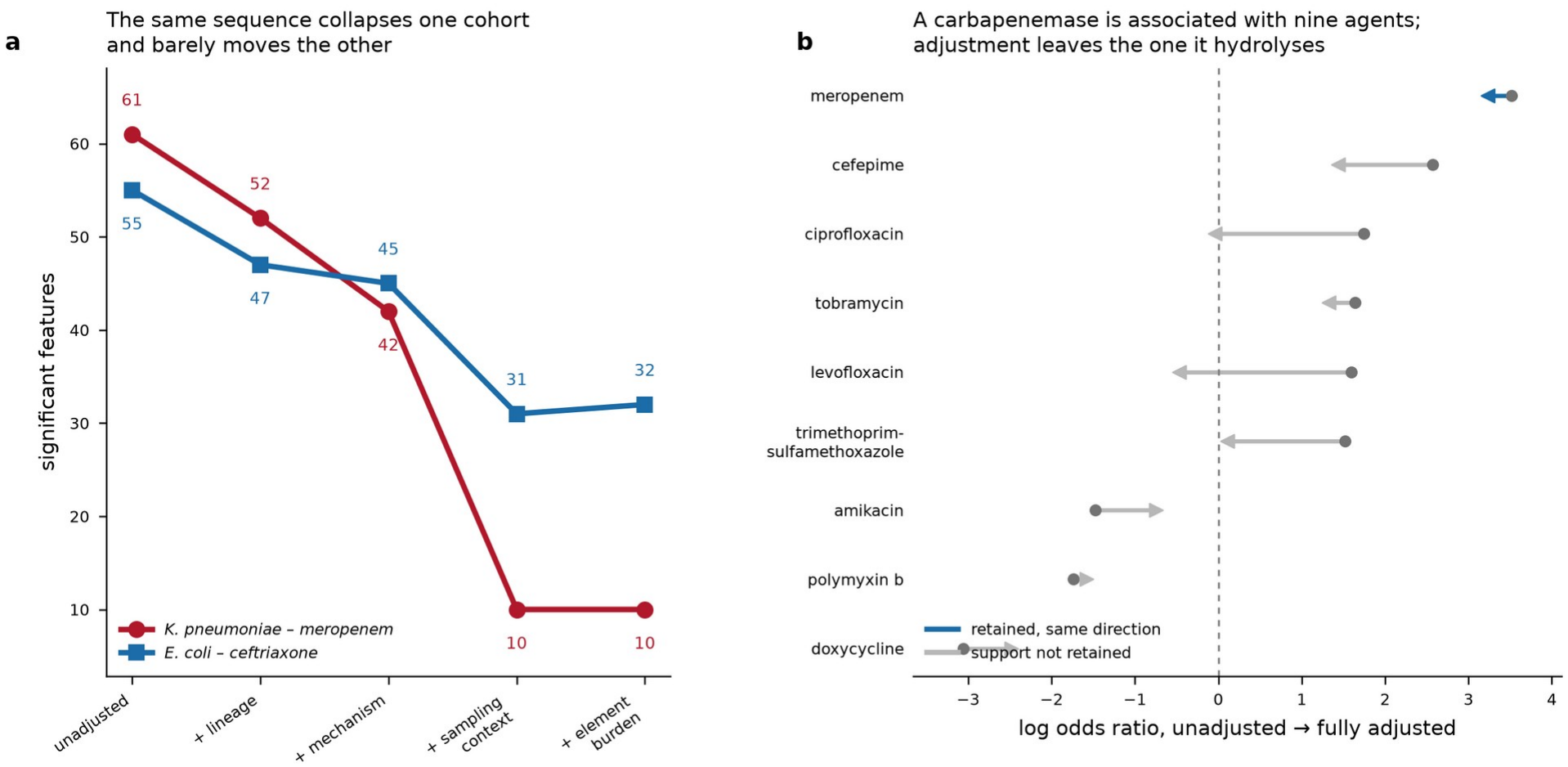
Two cohorts and one determinant show what aggregate counts conceal. (**a**) Significant features at each step for *Klebsiella pneumoniae* against meropenem (985 isolates, 114 features) and *Escherichia coli* against ceftriaxone (7,012 isolates, 87 features). Totals include emergent and reversed tests, and the ceftriaxone sequence is not monotone. (**b**) *bla*_KPC-3_ in *K. pneumoniae*: baseline and fully adjusted log odds ratios for each of the nine antibiotics against which it was significant before adjustment, from the 28 it was tested against. Blue marks the single association retaining support in its original direction.

## Discussion

Across the 100 organism-antibiotic pairs eligible for four-layer analysis, about one fifth of baseline-significant associations retained support in the original direction. Retention differed by organism, and so did the layer contributing most to the change in coefficient. These statements describe fitted associations. **A loss of statistical support under adjustment does not establish that the underlying relationship is biologically spurious**, and retention does not establish that it is causal.

### Reason behind the shift in estimates

Several processes contribute, and the fitted decomposition does not separate them. A lineage term captures shared ancestry only as well as the available sequence types resolve it, and that resolution differs across bacterial groups. Co-carried determinants may be alternative mechanisms, markers of a shared genomic background, or parts of one acquisition event. An allele-versus-rest comparison places carriers of sibling alleles in the reference group, which can remove a real signal rather than a confounded one - the *bla*_KPC-2_ and *bla*_SHV-12_ results are of this kind. Sampling variables encode laboratory and surveillance practice as well as place and time. Genome-level MGE burden reflects genomic background but can also arise partly through resistance acquisition itself.

Two statistical properties also contribute and are easy to misread as confounding. First, conditional odds ratios are **non collapsible**: adding a predictor changes the conditional odds ratio even when that predictor is independent of the exposure, so part of the movement we observe is a property of the estimand rather than of the data. Second, adjustment costs precision. The magnitude-precision decomposition bounds the second: for about two thirds of tests that lost significance, the estimate moved more than its standard error did. Neither property is eliminated by the design, and both are reasons to read the change in support as a description of the fitted models rather than as a measurement of bias removed.

### Population-structure correction is necessary but not sufficient

Lineage led the attribution for the smallest share of tests of any layer, and the three layers that are rarely modelled - mechanism co-occurrence, sampling structure and mobile-element burden - together led for 84.8%. This is not an argument that ancestry correction is unnecessary; it removed support from 616 tests at its own step and led in more than half of *P. aeruginosa* tests. It is an argument that it is not sufficient, and that which layer matters most is not transportable between organisms. A correction strategy read off a published analysis in another species carries no assurance of addressing the dominant source of dependence in the cohort at hand.

### Retention and recurrence measure different things

Of 678 retained associations, 292 could be tested across sampling blocks and 49 recurred in two or more. It would be a misreading to treat the remainder as refuted. An association that retains support within a cohort but does not recur across its blocks may be **local** - present in the sampled population, conditional on context that does not extend to the next block. For a field whose purpose is anticipating resistance in the next isolate, that distinction matters more than the headline retention figure. These remain internal checks: candidate features were selected on the pooled data, so they bound recurrence from above rather than estimating transfer to an independent cohort, which would require selection and specification without access to that cohort.

### Reporting consequences

Three changes follow and none requires new data. Report the baseline and adjusted coefficients with their uncertainty, the testing family, and the number of sampling blocks that can support a comparison; a single retention percentage conceals sign reversals and fits that became inestimable. Report estimability alongside significance, so that a determinant dropped from a model is distinguishable from one tested and found null - 52 tests in the eligible set and 67 overall fall in that category and would otherwise be invisible. And measure the relevant dependence structure in the cohort being analysed rather than assuming a published correction transfers.

### Limitations of our work

Lineage is pooled sequence type rather than kinship, and its resolution differs between organisms. Region can proxy the submitting laboratory as well as geography. The permutation diagnostic conditions on the baseline-selected feature family and preserves lineage-by-region structure only; it does not establish programme-wide false discovery control. Phenotypes are submitter-reported interpretive calls made under heterogeneous break-point standards, with intermediate results excluded rather than reclassified. Burden values missing from the model frame were substituted with zero, and confirming that each substitution corresponds to a certified screen is an accession-level provenance check. *E. faecium* contributed no analysed pair, so the study covers six of the seven ESKAPEE species. Block regressions use Firth fixed effects because block sample sizes do not support a random intercept, making them a stricter test within blocks than the primary specification is overall.

## Materials and Methods

### Cohort and feature selection

Assemblies with a submitter-reported antimicrobial susceptibility phenotype were obtained from the NCBI Pathogen Detection registry. The production registry included 16,479 assemblies, of which 13,899 had recorded completion across the five mobile-element tools, drawn from human (10,069), animal (2,930), food (1,151), environmental (194) and unknown-source (2,135) records; these are registry counts, with pair-specific composition reported separately. Six bacterial groups contributed analysed pairs. Each model used a binary susceptibility phenotype for one organism and one antibiotic: submitter calls of resistant and nonsusceptible were coded 1 and susceptible 0, while intermediate, susceptible-dose-dependent and uninterpreted records were excluded rather than reclassified. Phenotypes were interpreted by the submitting laboratory under CLSI, EUCAST, NARMS or SFM breakpoints as recorded in the registry; breakpoint edition is not recorded per record. Candidate features were binary indicators present in at least ten and absent in at least ten isolates of the model frame.

### Association models and estimability

We fitted a baseline logistic model and added pooled sequence-type lineage, resistance mechanism, sampling epidemiology and genome-level MGE burden cumulatively. Sequence types occurring fewer than ten times were pooled. The engine fitted an unpenalised logistic baseline and used a lineage random intercept when lineage was included and more than two pooled levels remained; otherwise it used ordinary logistic regression without the random intercept. The mechanism covariates counted testable features matching carbapenemase- and extended-spectrum β-lactamase-related annotation patterns, **with the feature under test removed from its own count before fitting**, so that no determinant was partly adjusted for itself. Sampling epidemiology comprised pooled region (six levels over 67 countries), collection era, isolation source and host. The burden layer comprised log-transformed counts of MOB-suite reconstructed plasmids and insertion sequences plus untransformed replicon-hit and integron counts; burden describes the genome, and gene-specific plasmid placement was analysed separately among carriers.

A fit was treated as estimable when the coefficient and its standard error were finite, the standard error was below 10 and the absolute log odds ratio below 15. Benjamini-Hochberg adjustment was applied within each pair and model step, with q < 0.05 defining significance. We distinguished same-direction retention, significant reversals, estimable tests becoming nonsignificant, and fits becoming inestimable; final significant tests without baseline significance were classified separately. Pooled rates use feature-pair counts and pair medians are taken over pairs with at least one baseline signal.

The feasibility ratio was the number of minority-class outcomes per full-model parameter. The primary analysis used the 100 pairs with a ratio of at least five, including 68 at ten or more. The all-pair summaries include 42 additional fitted pairs below five. Nine candidate pairs were excluded before fitting (Table 1).

**Table 1.** Same-direction retention by analysis set.

| **Fitted analysis set** | **Pairs** | **Baseline-significant tests** | **Same-direction retention** |
|---|---|---|---|
| At least 5 outcomes per parameter | 100 | 3,350 | 678 (20.2%) |
| At least 10 outcomes per parameter | 68 | 2,776 | 605 (21.8%) |
| All fitted pairs | 142 | 3,767 | 740 (19.6%) |

The 68-pair set is nested within the 100-pair set, which is nested within the 142 fitted pairs.

**Table 2.** Direction-matched recurrence within the registry.

| **Outcome** | **Count** | **Denominator** | **Percentage** |
|---|---|---|---|
| Eligible for a block comparison | 292 | 678 | 43.1% |
| Significant in at least one block | 222 | 292 | 76.0% |
| Significant in at least two blocks in one split | 49 | 292 | 16.8% |

The recurrence rows use the subset of same-direction retentions with at least two estimable block fits in a qualifying region or era split.

### Attribution, sensitivity and block checks

Shapley contributions were obtained from all 16 subsets of the four adjustment layers, with the change in absolute log odds ratio as the value function. Signed contributions sum to the endpoint change by the efficiency identity, and the largest signed contribution defines the leading layer for a test; tests failing the identity to within 10^-8^ were excluded. The magnitude-precision decomposition uses the identity that the change in log absolute Wald statistic equals the change in log absolute coefficient minus the change in log standard error, and compares the absolute size of the two terms. Specification stability compared the primary random-intercept fit against Firth fixed-effect lineage, country in place of region, and linear year in place of era, within the baseline-selected feature family. Region and era block analyses used Firth logistic regression within blocks carrying at least 25 observations in each outcome class; results were deduplicated across split types by taking the largest number of direction-matched significant block estimates within any one qualifying split with at least two estimable fits. Block permutation shuffled the phenotype within lineage-by-region blocks.

Analyses used R with lme4 for random-intercept fits and logistf for Firth-penalised fits. All reported quantities come from a single run of the corrected specification.

## Data and Code Availability

All data used in this study were obtained from publicly available databases. Supplementary data including the input data and the tools used - along with the exact codes and commands used. All results obtained during the course of the current work are available at: https://doi.org/10.6084/m9.figshare.35357863

## Acknowledgments and Declarations

The authors acknowledge the UGC for Non-NET fellowship and CUHP foproviding the lab space and computational infrastructure.

## Author Contributions

MK conceptualized the work and AT carried out the research. The data analysis and manuscript writing was carried out jointly by MK and AT.

